# Lifetime Psychedelic Use Among Adults with Opioid Use Disorder: Nationally Representative Prevalence Estimates from the 2024-2025 NSDUH

**DOI:** 10.64898/2026.12.03.26369500

**Authors:** Sandeep M. Nayak, Andrew Yockey, Matthew Nielsen Dick, Albert Garcia-Romeu, Akhil Anand, Brian Barnett

## Abstract

**Background:** Psilocybin is increasingly being tested as treatment for opioid use disorder (OUD); we know little regarding lifetime prevalence of psychedelic use among people with OUD. This is relevant for trials, where prior experience can shape expectations and weaken blinding. We estimated lifetime psychedelic use among US adults with OUD.

**Methods:** We used pooled data from 88,887 adults in the nationally representative 2024 and 2025 National Surveys on Drug Use and Health. Past-year OUD was based on DSM-5 criteria. We calculated survey-weighted prevalence of lifetime psilocybin use and of any classic psychedelic use (psilocybin, lysergic acid diethylamide, mescaline or peyote, or dimethyltryptamine), and prevalence ratios (PRs) comparing adults with and without OUD. Among adults with OUD, we compared demographic groups and severity and treatment markers: fentanyl use, overdose reversal treatment, medication for OUD (MOUD), and OUD severity.

**Results:** Of 1,408 adults with OUD, 26.9% (95% CI 22.9–30.9%) had used psilocybin, compared with 12.8% (12.3–13.3%) of adults without OUD (PR 2.10, 1.80–2.46). More than a third (37.6%) had used a classic psychedelic. Use was less common among adults aged 35 and older and among non-Hispanic Black and Hispanic adults. It was more common among people who had used fentanyl (44.9% vs 22.8%) and it climbed with severity, from 21.5% in mild to 40.1% in severe OUD.

**Conclusions:** Psychedelic experience is common among US adults with OUD. Trials of psychedelics for OUD should ask about prior use and account for it.

## 1. Introduction

Despite a recent and historically large decline in overdose mortality, opioids were involved in 54,045 overdose deaths in 2024 and remain among the leading causes of injury-related mortality in the United States (Garnett and Miniño, 2026). Although effective medications for opioid use disorder (OUD) are available (e.g. buprenorphine, methadone, naltrexone), sustained remission remains elusive for many patients, underscoring the need for novel therapeutic approaches (Volkow and Blanco, 2021). This is particularly relevant with the proliferation of fentanyl, the potency of which may lessen the protection offered by these standard treatments for OUD. Classic psychedelics such as psilocybin are currently under FDA review as a novel treatment for depression, consistent with growing evidence of rapid antidepressant effects (Goodwin et al., 2022; Raison et al., 2023). They have also shown preliminary promise across several substance use disorders, including alcohol, tobacco, and cocaine use disorder (Bogenschutz et al., 2022; Hendricks et al., 2026; Johnson et al., 2026). To date research on classic psychedelics in treating OUD has been limited. Savage and McCabe (1973) demonstrated that a single high dose of LSD in the context of a 6-week residential treatment program produced significantly greater reductions in opioid use up to 12 months post-treatment compared to a treatment-as-usual control in formerly incarcerated individuals with a history of chronic heroin use. However, methodological limitations limit interpretation of these findings. We recently completed a randomized trial of psilocybin for OUD in patients taking buprenorphine (NCT06067737). Reported use of psilocybin has risen sharply in the United States over the past decade, with lifetime adult prevalence rising from 10.0% in 2019 to 12.1% in 2023, and past-year use increasing 44% among young adults and 188% among adults aged 30 and older over the same period (Rockhill et al., 2025). In 2024, an estimated 8 million U.S. individuals had used psilocybin in the past year (Yang et al., 2026). This increase in use is relevant when looking at the broader context of psychedelics, specifically psilocybin, becoming more accepted as a potential mental health treatment.

Prior epidemiological work has documented substantial overlap between histories of psychedelic and opioid use. In a nationally representative sample collected from 2015-2018, approximately 62.5% of adults who reported lifetime heroin use also reported lifetime psilocybin use, compared with a general population lifetime prevalence of 9.7% (Yockey and King, 2021). However, fewer than half of adults who have ever used heroin meet criteria for a lifetime DSM-IV heroin use disorder (abuse or dependence; 42.7% in 2012-2013) (Martins et al., 2017). A growing proportion of adults with current OUD report no heroin use, instead using prescription opioids or illicitly manufactured fentanyl. Lifetime heroin use is thus a fundamentally different denominator than current Diagnostic and Statistical Manual of Mental Disorders, 5th Edition (DSM-5) OUD, and these estimates predate both the fentanyl era and recent surge in psilocybin use.

Prior National Survey on Drug Use and Health (NSDUH)-based studies have examined psychedelic use in opioid-involved populations, beyond those with OUD. Pisano et al. (2017) reported specifically psilocybin use in 33.6% of lifetime illicit opioid users, and any psychedelic use in 44.7%, a sample defined by any lifetime non-medical opioid use regardless of OUD status. Additionally, this study found that among lifetime illicit opioid users, use of a psychedelic was associated with significantly lower risk of past year opioid abuse or dependence, suggesting psychedelics may have protective effects against opioid abuse and dependence (Pisano et al., 2017). Similarly, Jones et al. (2022) examined psychedelic use as a predictor of OUD risk, finding that lifetime psilocybin use was associated with significantly lower odds of OUD, but did not characterize psychedelic use prevalence within the OUD population. Yang et al. (2026) recently reported correlates of past-year psilocybin use in the 2024 NSDUH, finding that past-year use of most substances, including cannabis, hallucinogens, and cocaine, were associated with psilocybin use, though such associations were not evident for prescription pain reliever misuse, and the study did not stratify by OUD status. In the general adult population, Barnett et al. (2024) found that perceived risk of trying LSD declined from 2015 to 2019 but remained high, with most adults rating it as risky and Black adults more likely than other groups to perceive it as risky. Ehmann et al. (2026) used the 2023 NSDUH, DSM-IV severity, and unweighted structural equation models to examine psychedelic use and OUD severity, finding lower OUD severity among mescaline/peyote users, and higher OUD severity in users of other psychedelics including psilocybin, though they did not report weighted prevalence of psychedelic use among adults with OUD. Taken together, these studies suggest an inverse relationship between psychedelic use and OUD risk, but none estimated how common prior psychedelic exposure is among adults who currently have OUD, which is who enrolls in trials. To our knowledge, no published study has reported prevalence estimates of lifetime psychedelic use among adults meeting current DSM-5 OUD criteria.

This is particularly relevant for ongoing clinical trials, informing expectations about participants’ prior experience with the study drug. Past experience has widely recognized implications for openness to treatment, expectancy, generalizability, and compounds the functional unblinding that already characterizes psychedelic trials (Nayak et al., 2023; Nayak and Zahid, 2026). The phase 3 MDMA for PTSD trials were critiqued for potentially biased samples in which up to 40% had previously taken MDMA (Mustafa et al., 2024). However, high rates of prior psychedelic use may be common in OUD, particularly among those who have taken fentanyl.

Using pooled 2024 and 2025 NSDUH data — the most recent nationally representative surveys, spanning the fentanyl era and the recent rise in psilocybin use — we report the first survey-weighted estimates of lifetime psychedelic use among US adults with current DSM-5 OUD, compare them with the general adult population, and examine variation by demographic characteristics and across markers of OUD severity

## 2. Methods

### 2.1 Data Source

We analyzed pooled data from the 2024 and 2025 NSDUH, an annual cross-sectional household survey of the civilian, non-institutionalized U.S. population, sponsored by the Substance Abuse and Mental Health Services Administration (SAMHSA) and conducted under contract by RTI International. NSDUH uses a state-based, multistage area-probability sample with oversampling of adolescents and young adults. Respondents completed the survey throughout the year via web or in-person interview, self-administering sensitive items online or via audio computer assisted self-interviewing (ACASI). The 2024 NSDUH had an overall weighted response rate of 11.3% and an interview response rate of 51.5% (Center for Behavioral Health Statistics and Quality, 2025); the 2025 NSDUH had an overall weighted response rate of 8.5% and an interview response rate of 53.8% (Center for Behavioral Health Statistics and Quality, 2026). TCompiling the two files yielded an analytic sample of 88,887 adults aged ≥18. There were no overlapping participants in these two years.

#### 2.1.1 Opioid Use Disorder

Past-year DSM-5 OUD was identified from the NSDUH diagnostic variable *ud5opiany2*, a revised recoded variable introduced in the 2024 survey. This variable was comparable across the 2024 and 2025 samples but not earlier years, and classifies respondents as having past-year OUD if they met ≥2 of 11 DSM-5 criteria for heroin or prescription opioid use. Among OUD+ respondents, past-year fentanyl use was defined as any past-year use of prescription fentanyl products (*fentanyyr2*: Duragesic, Fentora, generic fentanyl, or misuse of other fentanyl-containing pain relievers) or of illegally made fentanyl (*imfyr*), each a recoded binary variable.

#### 2.1.2 Psychedelic Use

Lifetime use of psilocybin was coded from the raw item *psilcy* (1 or 3 = ever used, 2 or 91 = never used; 94/97/85 treated as missing), consistent with 2024 and 2025 NSDUH codebook specifications. Lifetime use of LSD (*lsd*), MDMA/ecstasy (*ecstmolly*), DMT/AMT/Foxy (*dmtamtfxy*), and mescaline or peyote (*mesc, peyote*; either item counted) was coded using the same response scheme.A composite variable for lifetime use of any classic psychedelic was defined as lifetime use of psilocybin, LSD, mescaline or peyote, or DMT; MDMA was not included due to its distinct pharmacology, and is reported separately. Past-year LSD use was derived from *lsdyr*, a binary item. Past-year psilocybin use was assessed using the recoded binary variable *psilcyyr* (0 = did not use in the past year, 1 = used within the past year), introduced in the 2024 NSDUH.

#### 2.1.3 Age at First Use (2025 only)

Age at first use items (imputation-revised age variables for psilocybin, LSD, mescaline, peyote, and DMT/AMT/Foxy, and for heroin and pain reliever misuse) are available in the 2025 public use file only, so this secondary analysis used 2025 data. Age at first classic psychedelic use was the earliest reported age across the five classic psychedelic items, and age at first opioid use was the earlier of first heroin use and first pain reliever misuse (valid ages 1 to 100). Among adults with valid ages for both, we compared the order of first classic psychedelic and first opioid use (psychedelic first, same age, opioid first) and the mean difference in ages, by OUD status. Mean age at first classic psychedelic use among lifetime users was compared by OUD status using survey-weighted linear regression adjusted for current age group. In 2025, respondents who reported lifetime use of only one specific hallucinogen were asked about age at first use for any hallucinogen, which NSDUH then assigned to that specific hallucinogen, so the earliest of the five ages reflects all classic psychedelic users. Because both measures are conditional on lifetime use, and the order analysis is further restricted to adults who had misused an opioid, these analyses are descriptive.

### 2.2 Statistical Analysis

All analyses incorporated NSDUH’s complex stratified multistage probability sampling design using the survey package in R. Survey design variables (PSU: *verep*; strata: *vestr_c*) and analytic weights (*analwt2_c*) were applied as specified in the NSDUH documentation. To pool the two survey years, each respondent’s analysis weight was divided by two (so that estimates represent an average annual population), and strata and primary sampling units were made unique to each year. To check that pooling was reasonable, we compared key estimates between survey years among adults with OUD using survey-weighted logistic regression with a term for year (Supplementary Table S1). OUD, fentanyl, medication, and severity indicators are NSDUH-provided recoded variables; psychedelic use items were coded from raw responses, with missing responses excluded. Survey-weighted prevalence estimates with 95% confidence intervals were computed using *svymean()*. Prevalence ratios (PRs) with 95% CIs comparing adults with versus without OUD were estimated via survey-weighted log-binomial regression (*svyglm*, log link, quasibinomial family). Demographic predictors of lifetime psilocybin use among OUD+ adults were examined using survey-weighted Poisson regression with a log link and quasipoisson variance function, which yields prevalence ratios directly interpretable as relative prevalences. A log-binomial model was initially specified but failed to converge due to sparse cells; the quasipoisson approach produces identical point estimates with robust standard errors (Zou, 2004). Covariates included sex, age group, race/ethnicity, household income, and educational attainment (*eduhighcat*). To examine psychedelic exposure across a gradient of opioid use severity, OUD+ adults were further stratified by past-year fentanyl use (*fentanyyr2* or *imfyr*; any prescription fentanyl product or illegally made fentanyl use, binary 0/1) and receipt of overdose reversal medication (*irsutodrvmed*; binary 0/1), both introduced or revised in the 2024 NSDUH. Survey-weighted prevalence of lifetime psychedelic use was estimated separately within each subgroup. Receipt of medications for opioid use disorder (MOUD) was defined as past-year receipt of buprenorphine (*rxbuprany2*) or methadone (*rxmtdnany2*), or both. OUD severity was assessed using the NSDUH recoded variable *svyropiany2* (1 = mild, 2 = moderate, 3 = severe, 4 = no past-year disorder), based on DSM-5 criteria for opioid use disorder. Survey-weighted prevalence of lifetime psychedelic use was estimated separately within each severity category.

This study used publicly available, de-identified data from the 2024 and 2025 NSDUH public use files, with no participant contact. The Johns Hopkins Medicine Institutional Review Board determined that it did not constitute human subjects research under DHHS or FDA regulations (IRB00569490; June 18, 2026).

## 3. Results

### 3.1 Sample

The pooled analytic sample comprised 88,887 adults, of whom 1,408 (1.5% weighted; 808 in 2024 and 600 in 2025) met criteria for past-year DSM-5 OUD. Main estimates were similar across survey years (Supplementary Table S1).

### 3.2 Lifetime Psychedelic Use

Survey-weighted prevalence estimates and prevalence ratios are presented in Table 1. Lifetime psilocybin use was reported by 26.9% (22.9–30.9%) of adults with past-year OUD, compared with 12.8% (12.3–13.3%) of adults without OUD (PR = 2.10 (1.80–2.46)). Lifetime LSD use was reported by 28.4% (24.3–32.5%) of OUD+ adults vs. 11.1% (10.7–11.5%) of OUD− adults (PR = 2.56 (2.19–2.99)). Any classic psychedelic use (psilocybin, LSD, mescaline or peyote, or DMT) was endorsed by 37.6% (33.0–42.2%) of OUD+ adults vs. 16.3% (15.8–16.8%) of OUD− adults (PR = 2.30 (2.02–2.62)). MDMA use was endorsed by 27.1% (23.4–30.8%) of OUD+ adults vs. 8.1% (7.8–8.5%) of OUD− adults (PR = 3.33 (2.87–3.87)). Lifetime prevalence ratios ranged from 2.10 for psilocybin to 5.20 for DMT.

**Table 1.**
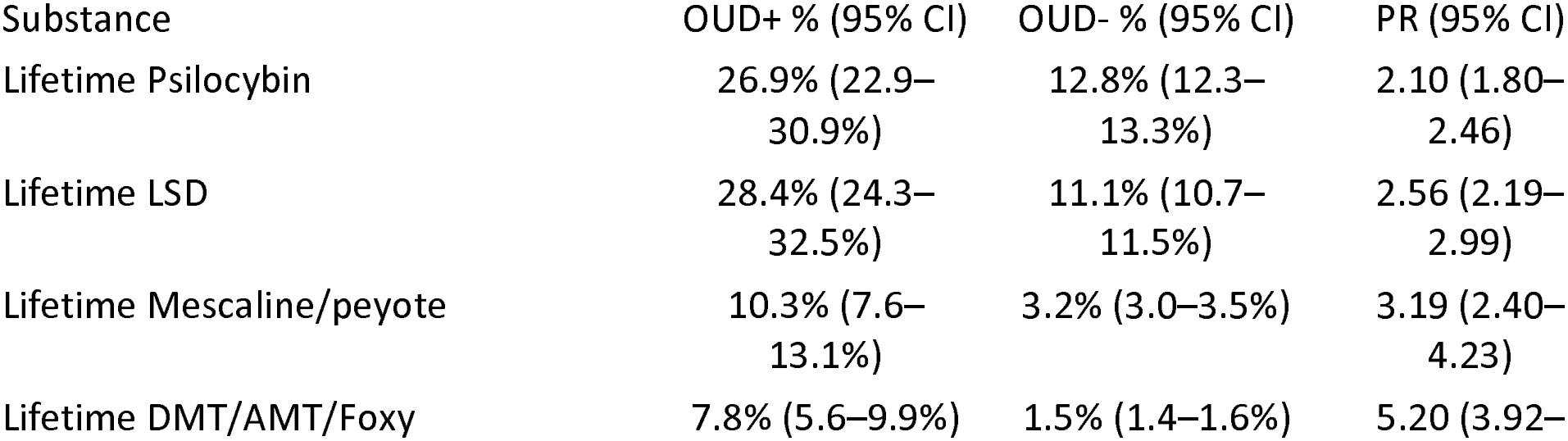
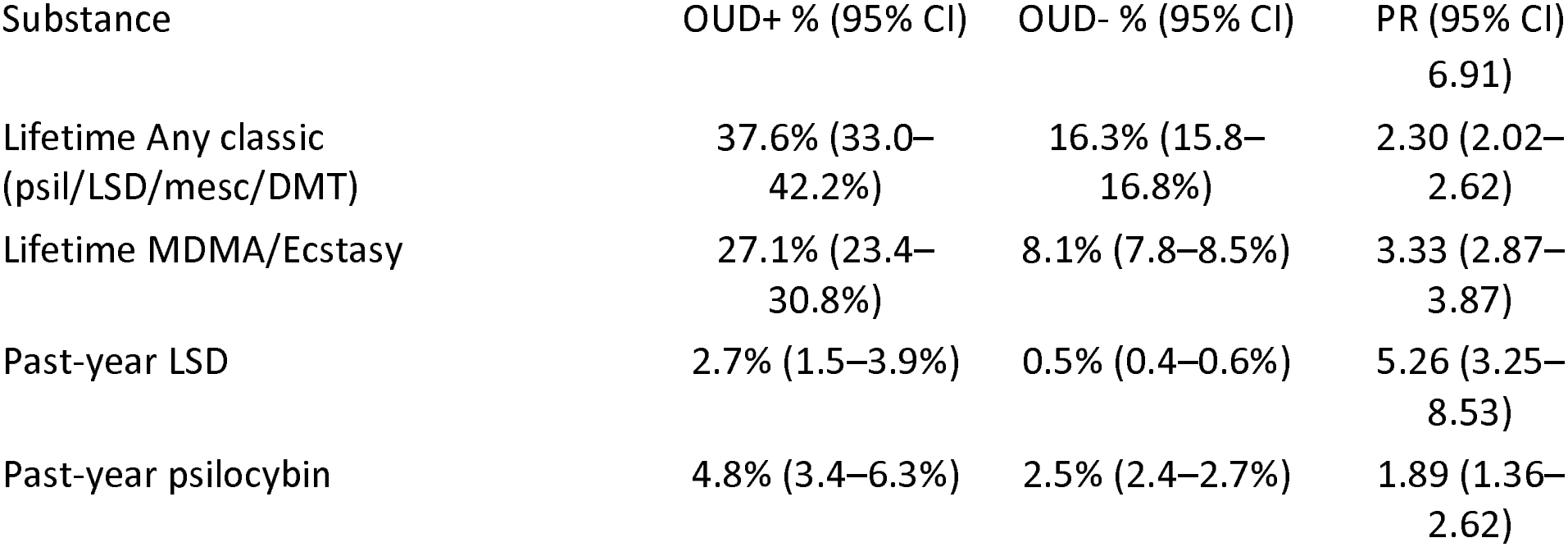
Survey-weighted prevalence of lifetime and past-year psychedelic use by OUD status, pooled NSDUH 2024-2025. PR = prevalence ratio (OUD+ vs. OUD-) from survey-weighted log-binomial regression. Classic composite = psilocybin, LSD, mescaline or peyote, or DMT.

| Substance | OUD+ % (95% CI) | OUD- % (95% CI) | PR (95% CI) |
|---|---|---|---|
| Lifetime Psilocybin | 26.9% (22.9–30.9%) | 12.8% (12.3–13.3%) | 2.10 (1.80–2.46) |
| Lifetime LSD | 28.4% (24.3–32.5%) | 11.1% (10.7–11.5%) | 2.56 (2.19–2.99) |
| Lifetime Mescaline/peyote | 10.3% (7.6–13.1%) | 3.2% (3.0–3.5%) | 3.19 (2.40–4.23) |
| Lifetime DMT/AMT/Foxy | 7.8% (5.6–9.9%) | 1.5% (1.4–1.6%) | 5.20 (3.92–6.91) |
| Substance | OUD+ % (95% CI) | OUD- % (95% CI) | PR (95% CI) |
| Lifetime Any classic (psil/LSD/mesc/DMT) | 37.6% (33.0–42.2%) | 16.3% (15.8–16.8%) | 2.30 (2.02–2.62) |
| Lifetime MDMA/Ecstasy | 27.1% (23.4–30.8%) | 8.1% (7.8–8.5%) | 3.33 (2.87–3.87) |
| Past-year LSD | 2.7% (1.5–3.9%) | 0.5% (0.4–0.6%) | 5.26 (3.25–8.53) |
| Past-year psilocybin | 4.8% (3.4–6.3%) | 2.5% (2.4–2.7%) | 1.89 (1.36–2.62) |

### 3.3 Past-Year Psychedelic Use

Past-year LSD use was reported by 2.7% (1.5–3.9%) of OUD+ adults, compared with 0.5% (0.4–0.6%) of OUD− adults (PR = 5.26 (3.25–8.53)). Past-year psilocybin use was reported by 4.8% (3.4–6.3%) of OUD+ adults compared with 2.5% (2.4–2.7%) of OUD− adults (PR = 1.89 (1.36–2.62)).

### 3.4 Demographic Predictors

Table 2 presents demographic predictors of lifetime psilocybin use among OUD+ adults, mutually adjusted for the listed characteristics. Characteristics significantly associated (p < 0.05) with lower prevalence were: Age 35-49 (PR 0.42 (0.28–0.65), p < 0.001); Age 50+ (PR 0.22 (0.12–0.42), p < 0.001);

**Table 2.**
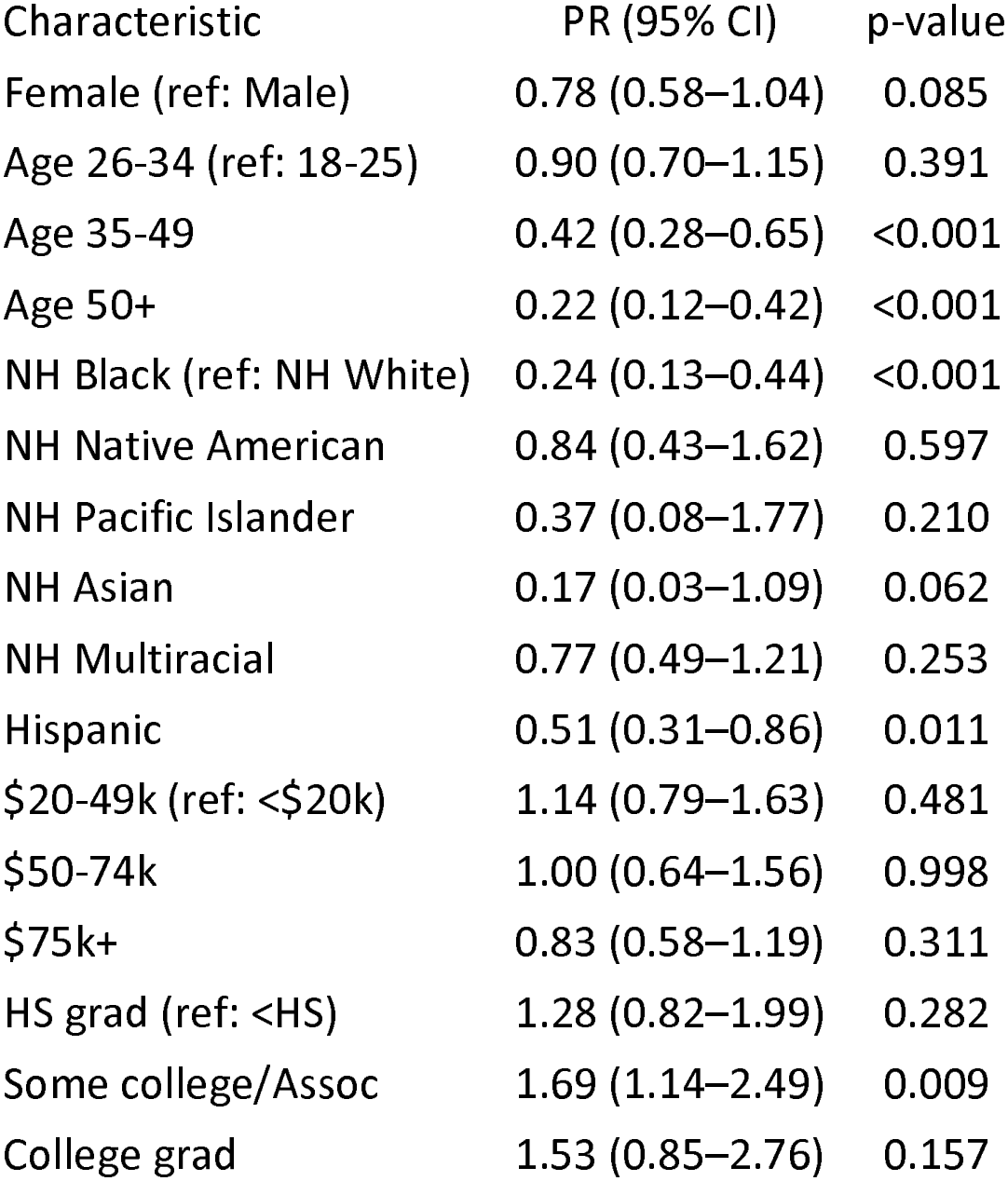
Demographic predictors of lifetime psilocybin use among adults with past-year OUD, pooled NSDUH 2024-2025. PR = prevalence ratio from survey-weighted Poisson regression with log link (quasipoisson family). Reference categories in parentheses.

| Characteristic | PR (95% CI) | p-value |
|---|---|---|
| Female (ref: Male) | 0.78 (0.58–1.04) | 0.085 |
| Age 26-34 (ref: 18-25) | 0.90 (0.70–1.15) | 0.391 |
| Age 35-49 | 0.42 (0.28–0.65) | <0.001 |
| Age 50+ | 0.22 (0.12–0.42) | <0.001 |
| NH Black (ref: NH White) | 0.24 (0.13–0.44) | <0.001 |
| NH Native American | 0.84 (0.43–1.62) | 0.597 |
| NH Pacific Islander | 0.37 (0.08–1.77) | 0.210 |
| NH Asian | 0.17 (0.03–1.09) | 0.062 |
| NH Multiracial | 0.77 (0.49–1.21) | 0.253 |
| Hispanic | 0.51 (0.31–0.86) | 0.011 |
| \$20-49k (ref: <\$20k) | 1.14 (0.79–1.63) | 0.481 |
| \$50-74k | 1.00 (0.64–1.56) | 0.998 |
| \$75k+ | 0.83 (0.58–1.19) | 0.311 |
| HS grad (ref: <HS) | 1.28 (0.82–1.99) | 0.282 |
| Some college/Assoc | 1.69 (1.14–2.49) | 0.009 |
| College grad | 1.53 (0.85–2.76) | 0.157 |

NH Black (PR 0.24 (0.13–0.44), p < 0.001); Hispanic (PR 0.51 (0.31–0.86), p = 0.011). Characteristics significantly associated with higher prevalence were: Some college/Assoc (PR 1.69 (1.14–2.49), p = 0.009). Other associations are presented in Table 2 but did not reach statistical significance.

### 3.5 Fentanyl Subgroup

Lifetime psychedelic use showed a stepwise gradient from adults without OUD, to OUD+ adults without past-year fentanyl use, to OUD+ adults with past-year fentanyl use. Among adults without OUD, lifetime psilocybin use was 12.8% (12.3–13.3%). Among OUD+ adults without past-year fentanyl use (n = 1068), lifetime psilocybin use was 22.8% (18.7–27.0%). Among OUD+ adults with past-year fentanyl use (n = 320), lifetime psilocybin use was 44.9% (36.0–53.8%) — 3.5 times the prevalence among adults without OUD and 2.0 times that among OUD+ adults without past-year fentanyl use. A consistent gradient was observed for LSD: lifetime use was 11.1% (10.7–11.5%) among adults without OUD, 23.9% (19.9–27.9%) among adults with OUD who did not use fentanyl, and 48.0% (37.4–58.5%) among OUD+ adults who used fentanyl. Corresponding estimates for any classic psychedelic use were 16.3% (15.8–16.8%), 32.0% (27.4–36.7%), and 61.8% (51.9–71.7%), respectively.

### 3.6 Overdose Reversal Subgroup

Among OUD+ adults who received overdose reversal medication in the past year (n = 112), weighted lifetime psilocybin use was 35.7% (23.2–48.3%), compared with 26.3% (22.1–30.5%) among those who did not (n = 1296). The corresponding estimates among OUD+ adults for lifetime use of any classic psychedelic were 46.5% (29.9–63.1%) compared with 37.0% (32.2–41.7%) among those who had not received overdose reversal medication. Confidence intervals were wide and estimates for the overdose reversal group should be interpreted cautiously given the small unweighted sample size.

### 3.7 Recent MOUD Subgroup

Among OUD+ adults receiving medications for OUD (buprenorphine or methadone; n = 492), weighted lifetime psilocybin prevalence was 42.4% (34.7–50.1%), compared with 20.7% (16.1–25.2%) among those not receiving medications (n = 894). For any classic psychedelic use, the corresponding estimates were 60.3% (51.8–68.7%) vs. 28.3% (22.9–33.8%).

### 3.8 Psychedelic Use by OUD Severity

Lifetime psilocybin prevalence was higher at each successive level of DSM-5 OUD severity. Among adults without OUD, lifetime psilocybin use was 12.8% (12.3–13.3%). Among those with mild OUD (n = 805), lifetime psilocybin use was 21.5% (16.2–26.7%); moderate OUD (n = 238), 30.5% (21.3–39.7%); and severe OUD (n = 365), 40.1% (30.8–49.4%) — 3.1 times the general population rate. For any classic psychedelic use, prevalence also rose at each successive severity level (16.3% (15.8–16.8%), 32.4% (26.0–38.8%), 38.1% (28.3–47.9%), and 52.5% (42.2–62.8%) for no OUD, mild, moderate, and severe OUD, respectively).

### 3.9 Age at First Use and Order of Initiation (2025 only)

Among 2025 lifetime classic psychedelic users, mean age at first use was 20.3 (18.6 to 21.9) years in adults with OUD (n = 274) and 21.1 (20.7 to 21.5) years in adults without OUD (n = 6865); the adjusted difference was -0.9 years (95% CI -2.5 to 0.7; p = 0.27). Among adults who had used both a classic psychedelic and an opioid (n = 151 with OUD, 687 without), first classic psychedelic use came before first opioid use in 76.7% (66.3 to 87.1%) of adults with OUD and 74.9% (69.0 to 80.9%) of adults without OUD. First opioid use came before first classic psychedelic use in 16.0% (8.5 to 23.6%) and 9.5% (5.6 to 13.5%), respectively, and both occurred at the same age in 7.3% (0.6 to 14.0%) and 15.5% (10.4 to 20.6%). The mean difference between age at first classic psychedelic use and age at first opioid use was -

6.5 (-8.7 to -4.3) years in adults with OUD and -7.3 (-9.1 to -5.5) years in adults without OUD (negative values indicate psychedelic use first).

## 4. Discussion

In this nationally representative sample of U.S. adults (pooled 2024 and 2025 surveys), 26.9% of adults with past-year DSM-5 OUD reported lifetime psilocybin use and 37.6% reported lifetime use of any classic psychedelic. These estimates are substantially higher than in the general adult population, where 12.8% reported lifetime psilocybin use, yielding a prevalence ratio of 2.10. To our knowledge, these are the first survey-weighted prevalence estimates of lifetime psychedelic use specifically among adults meeting current DSM-5 OUD criteria.

Prior work by Pisano et al. (2017) reported psilocybin use in 33.6% of lifetime illicit opioid users, somewhat higher than our estimate of 26.9% among adults with current DSM-5 OUD, likely related to differences in the populations under investigation. Pisano’s sample was defined by lifetime illicit opioid use under DSM-IV before fentanyl became widespread. However, our estimates more directly inform the kinds of individuals that might enroll in clinical trials of psilocybin for OUD. Given the increasing focus on functional unblinding in clinical trials of psychedelics, these data suggest potential challenges in clinical trials of psychedelics in patients with OUD. If efforts are made to limit the proportion of participants with psychedelic experience, these could lead to recruitment challenges in an already difficult to recruit and retain population.

Among OUD+ adults with past-year fentanyl use, lifetime psilocybin exposure was 3.5 times that reported in people without OUD and 2.0 times the rate in those with OUD who had not used fentanyl, consistent with fentanyl-involved OUD representing a more severe and longer-duration polysubstance use phenotype. Lifetime psilocybin exposure increased across DSM-5 OUD severity levels. This finding aligns with Ehmann et al. (2026), though that analysis included a separate assessment of mescaline use finding it was unique in being associated with lower OUD severity. Notably, their simple correlation for mescaline was positive before adjustment, which the authors note in their limitations as a possible suppression effect. In the present study, past-year fentanyl use and greater OUD severity were associated with greater prior psychedelic exposure, suggesting that clinical trial samples drawn from high-severity OUD populations will likely include high proportions of individuals with prior psychedelic experience, even relative to the broader OUD population, where psychedelic use is already over-represented relative to the general population.

Although psychedelic exposure increased with OUD severity in our data, this may appear inconsistent with prior work associating psychedelic use with lower odds of OUD (Argento et al., 2022; Jones et al., 2022; Pisano et al., 2017). These findings are not contradictory, as those studies estimated the odds of OUD among people who used psychedelics, whereas we estimated the prevalence of psychedelic use among people with OUD. It is likely that individuals with more severe OUD are simply more likely to use other substances including psychedelics.

This analysis has several limitations worth considering. All substance use data are self-reported and subject to recall bias, though NSDUH data have been shown to have a high level of concordance with confirmatory testing results (Harrison et al., 2007). A major limitation is that NSDUH excludes institutionalized, homeless, and incarcerated populations in its reporting. These populations bear a disproportionate burden of OUD and may have different psychedelic exposure histories. The manner by which NSDUH operationalizes several variables also creates limitations. The lifetime use category does not capture information about recency, dose, context, or intentionality of psychedelic use, all of which may be relevant to clinical interpretation, and the buprenorphine and methadone variables cannot distinguish prescribed from diverted use. Finally, weighted response rates were low, creating a possibility for nonresponse bias.

In conclusion, 26.9% of U.S. adults with OUD have lifetime psilocybin experience, with higher rates among those with markers of greater OUD severity such as fentanyl use. These findings provide an important epidemiological foundation for the design and interpretation of psychedelic trials for OUD. These findings suggest that prior psychedelic exposure is common enough in OUD populations to affect expectancy, blinding, and generalizability. Future work should test whether prior exposure moderates treatment response in OUD, and which types of prior experience matter.

Disclosures: SMN has received research support from Valor Philanthropic, 5th Generation, Reason For Hope, the Etheridge Foundation, Tito’s Handmade Vodka, and private philanthropists to the Johns Hopkins Center for Psychedelic and Consciousness Research. SMN has received consulting fees from Lykos Therapeutics, MMS Holdings, Resilient Pharmaceuticals and AbbVie. AGR is a paid scientific advisor to Otsuka Pharmaceutical Development & Commercialization Inc., and the Chair of the Scientific Advisory Board for Psyence BioMed. BSB holds stock options for CB Therapeutics and has previously held stock in AtaiBeckley Inc and GH Research in the past three years. In the past three years he has served or currently serves as an advisor for AbbVie, CB Therapeutics, GH Research, Livanova, Janssen Pharmaceuticals (Johnson & Johnson), and MindMed (Definium Therapeutics). He also receives monetary compensation for editorial work from DynaMed Plus (EBSCO Industries, Inc) and speaker’s fees from Toronto-Dominion Bank. AY, MND and AA have no disclosures to report.

## Data Availability

All data produced in the present work are contained in the manuscript.

## Supplementary Table S1

**Supplementary Table S1.**
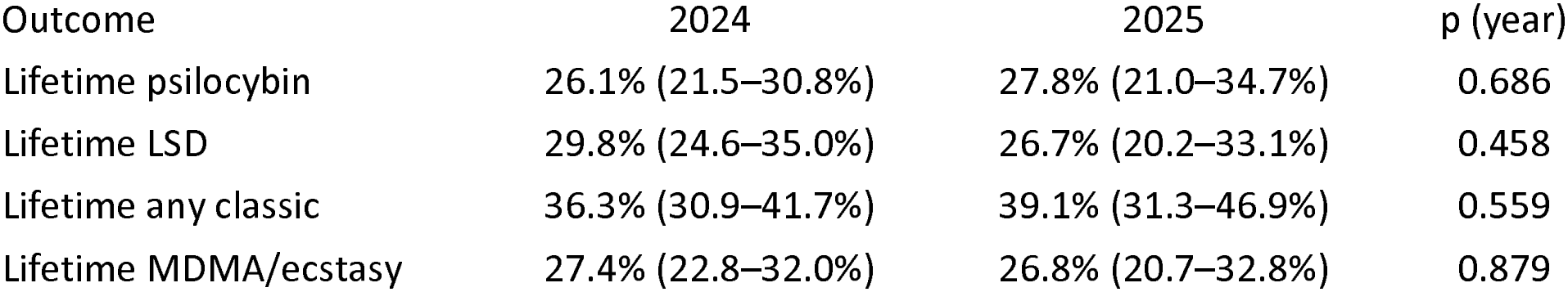
Survey-weighted lifetime psychedelic use among adults with past-year OUD, by NSDUH survey year (unweighted OUD+ n = 808 in 2024 and 600 in 2025). p (year) = Wald test for survey year from survey-weighted logistic regression.

