## Supplemental Table 1 for "Lifetime Psychedelic Use Among Adults with Opioid Use Disorder: Nationally Representative Prevalence Estimates from the 2024-2025 NSDUH"

### **Supplementary Table S1**

*Supplementary Table S1. Survey-weighted lifetime psychedelic use among adults with past-year OUD, by NSDUH survey year (unweighted OUD+ n = 808 in 2024 and 600 in 2025). p (year) = Wald test for survey year from survey-weighted logistic regression.*

| **Outcome** | **2024** | **2025** | **p (year)** |
| --- | --- | --- | --- |
| Lifetime psilocybin | 26.1% (21.5–30.8%) | 27.8% (21.0–34.7%) | 0.686 |
| Lifetime LSD | 29.8% (24.6–35.0%) | 26.7% (20.2–33.1%) | 0.458 |
| Lifetime any classic | 36.3% (30.9–41.7%) | 39.1% (31.3–46.9%) | 0.559 |
| Lifetime MDMA/ecstasy | 27.4% (22.8–32.0%) | 26.8% (20.7–32.8%) | 0.879 |
